# Vaccine schedule intensity and autism prevalence across countries: a reproduction and reanalysis of Coccia (2026a)

**DOI:** 10.64898/2026.12.14.26370369

**Authors:** Alexander Tsai

## Abstract

**Background:** In a cross-country ecological analysis of data from 12 high-income countries chosen from two ends of an autism prevalence ranking, Coccia (2026a) reported that autism prevalence was higher in countries with more intensive infant vaccination schedules. Because the autism estimates vary mainly between geographic regions, a design of this kind risks comparing regions rather than vaccine schedules.

**Methods:** I recovered the per-country values from Coccia’s (2026a) Figure 1 and reproduced the published regression estimates. I rebuilt the exposure index from WHO/UNICEF immunization schedules under 1,536 counting rules, and refitted the regression model across all countries with data, in subsets of countries, in 3,084 alternative sets of countries, and including Global Burden of Disease (GBD) region fixed effects.

Figure 1.
Log autism rate against log BIV_12_ (unadjusted), among all 195 countries Large outlined points are Coccia’s (2026a) 12 countries. Colors show GBD region: Coccia’s (2026a) 12 countries fall into high-income Asia Pacific, high-income North America and Australasia (shown together), and Western Europe; countries in all other regions are gray. Solid line depicts ordinary least squares fitted across all countries, with 95% confidence band (unadjusted model; slope 0.035). Dashed line depicts ordinary least squares fitted across Coccia’s (2026a) 12 countries (unadjusted model; slope 0.183). Index values use the primary counting rule, and autism rates are current WPR values, for all countries, including Coccia’s (2026a) 12.

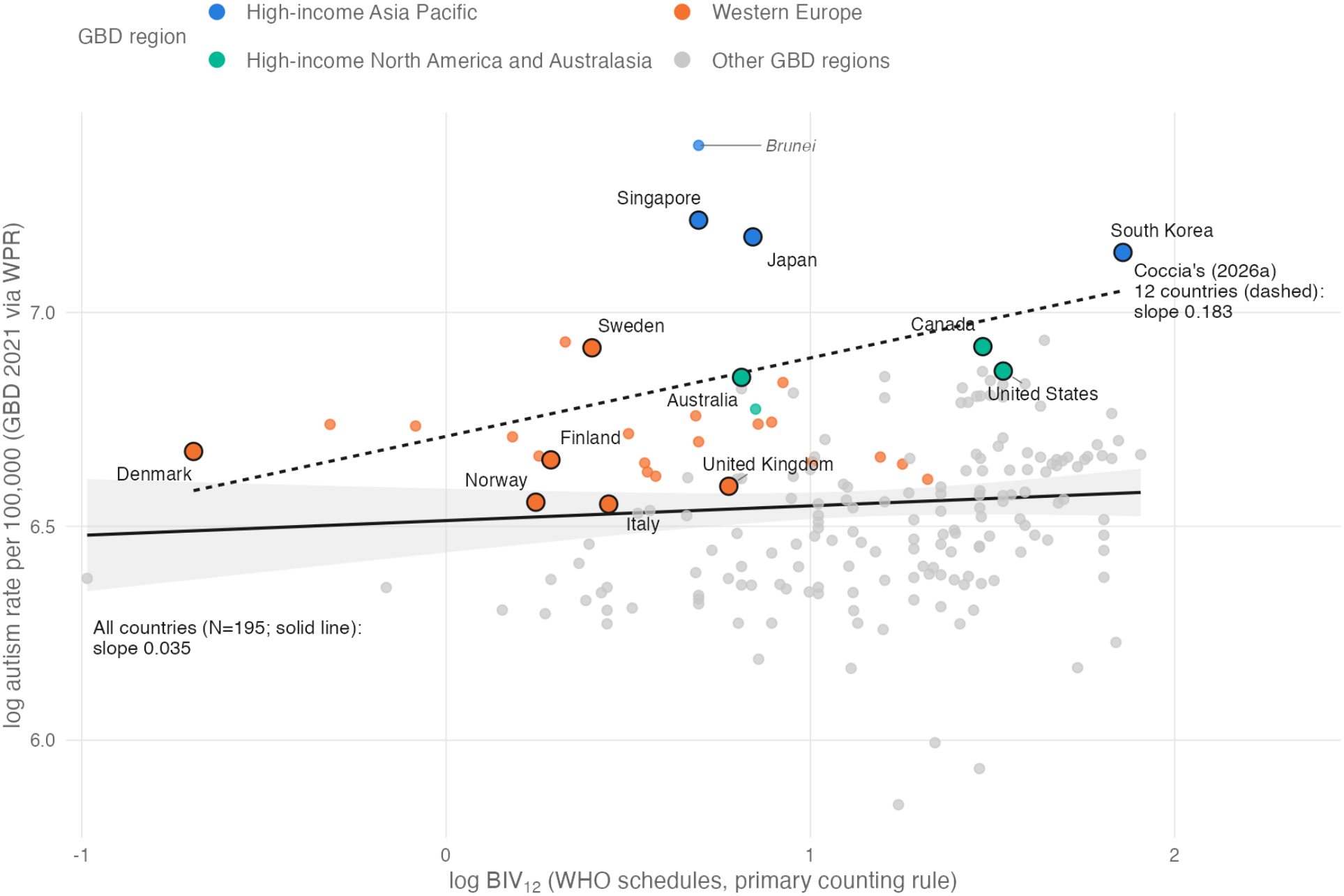

**Results:** The recovered values reproduced the published regression estimates (b=0.143; P=0.016). Across 195 countries, the elasticity was 0.031 (95% CI −0.027 to 0.090; or, −0.124 to 0.187 with standard errors clustered on GBD region). Depending on the counting rule, 0.6% to 3.3% of 3,000 random sets of 12 countries gave a t statistic as large as that generated by Coccia’s (2026a) 12 countries. None of the 41 applications of his extreme-groups design (with at least 10 countries) to other pools of countries gave a positive association at P<0.05. Coccia’s (2026a) 12 countries came from four GBD regions, and GBD region explained 90% of the between-country variance in the autism estimates. With GBD-region fixed effects, the coverage-adjusted elasticity among the 12 countries fell from 0.155 to 0.037 (95% CI −0.061 to 0.136), and across all countries it was 0.015 (95% CI −0.010 to 0.041).

**Conclusions:** By selecting countries from the two ends of the autism ranking, Coccia (2026a) in effect correlated modeled autism prevalence rates more with geography than with vaccine schedule intensity. The published association does not generalize to all countries with data, and where similar associations appear in larger groupings, they largely disappear when countries are compared within regions.

## Introduction

Coccia (2026a) conducted a cross-country ecological analysis of 12 high-income countries, reporting that higher autism prevalence rates correlate with more intensive infant vaccination schedules. For his exposure, he defined an “Age-adjusted Vaccine Burden Index” (BIV_12_), which combines the number of vaccines, the number of doses, and the mean age at vaccination appointments in the first year of life (Coccia, 2025a). He obtained outcome data from World Population Review (WPR) (World Population Review, 2026), a commercial rankings website that republishes all-age modeled prevalence estimates from the Global Burden of Disease (GBD) Study (GBD 2021 Diseases and Injuries Collaborators, 2024). Coccia (2026a) chose the 12 countries by “separating countries located at the upper and lower ends of the distribution of reported autism rates across advanced economies,” with the aim of controlling for “baseline health care excellence” (p. 4). In my opinion, selecting on extreme values of the outcome is the primary flaw in his analysis. Selection on the outcome does not by itself create a spurious association, but it amplifies whatever contrast separates the selected cases (Heckman, 1979; Geddes, 1990; Hernán et al., 2004). Because the GBD autism estimates vary primarily between geographic regions, selecting the countries with the highest and lowest estimates in effect selects regions, so that any regional difference in vaccine schedules manifests as an apparent association with autism prevalence. In this study, I first attempt to reproduce Coccia’s (2026a) findings. Then I demonstrate the sensitivity of his findings to alternative modeling choices and illustrate the flaw in his study design.

## Methods

### The original study

Coccia (2025a, 2026a) defined an “Age-adjusted Vaccine Burden Index” for the first 12 months of life:

BIV_12_ = (*V × D* / 12) / *AA*,

where *V* is the number of vaccines, *D* the number of doses, and *AA* the mean age in months at scheduled vaccination appointments. To estimate the association between vaccine schedule intensity and autism prevalence rates, Coccia (2026a) chose 12 high-income countries from the upper and lower ends of an autism-prevalence ranking. He then fitted a regression model specifying the log autism rate per 100,000 as the dependent variable and log BIV_12_ as the primary exposure, first unadjusted and then adjusted for log vaccine coverage (the 2020 mean of DTP3, MCV1 and Pol3 coverage). In a separate “generalization” analysis of 195 countries, he compared autism rates and vaccination coverage between OECD members and other countries, but he did not relate either to the index. Coccia (2026a) did not report his counting rules, per-country index values, or coverage values in the text of the manuscript or the supplementary appendix.^1^

### Recovering the published data

Because Coccia (2026a) neither shared the raw data nor reported the per-country BIV_12_ values in the article text, I recovered them from the 12 data points in his Figure 1, a raster scatterplot of log autism rate against log BIV_12_. I rendered the page at 400 dpi with Ghostscript. I located the plot frame and the axis tick marks from runs of dark pixels and calibrated pixel positions to axis values by linear regression on the tick positions. Then I identified the 12 red markers as connected components of red pixels of the expected size and shape, and took each marker’s centroid. Each marker was assigned to the nearest country label.

After recovering the values underlying the data points in the figure, I checked the recovered values against every regression statistic Coccia (2026a) reported for Figure 1, including the estimated regression coefficients, the group means of autism rate and of BIV_12_, and the mean lines drawn on the figure. I also checked them against the group means and standard deviations of BIV_12_ and autism rate, on both the original and the log scale, reported in an earlier preprint version of the study (Coccia, 2025a), the elasticity and *F* statistic reported in a later preprint version (Coccia, 2026c), and the mean index value Coccia (2026a) gave for Japan and South Korea.

To approximate Coccia’s (2026a) regression model adjusted for coverage, I used WHO/UNICEF estimates of national immunization coverage (WUENIC) for 2020, the year given in Coccia’s (2026a) Table 1. Pol3 is not included in the WHO export I used, so I took the mean of DTPCV3 and MCV1. Following Coccia (2026a), I also computed a bias-corrected and accelerated (BCa) bootstrap interval for the estimated elasticity from the unadjusted model (1,000 resamples).

**Table 1.** Reproduction of Coccia’s (2026a) estimates from values recovered from his Figure 1

| **Quantity** | **Coccia (2026a), as re-ported\*** | **Reproduction: estimate (95% CI), P-value** |
|---|---|---|
| ***Unadjusted model*** |  |  |
| Elasticity | b=0.14, P<0.05 (text: P=0.05) | b=0.143 (95% CI 0.033 to 0.253), P=0.016 |
| Elasticity, bootstrap BCa 95% CI (1,000 resamples) | 0.058 to 0.469; bias 0.021; P=0.048 | 0.061 to 0.334; bias 0.017 |
| Intercept | 6.83, P<0.001 | 6.830 (6.681 to 6.979), P<0.001 |
| R-squared | 0.46 | 0.455 |
| *F* (1, 10) | 8.34, P<0.05** | 8.35, P=0.016 |
| ***Coverage-adjusted model*** † |  |  |
| Elasticity | b=0.16, P<0.001 (text: P=0.001) | b=0.155 (95% CI 0.079 to 0.231), P=0.001 |
| Coverage coefficient | 5.51, P<0.01 | 5.32 (1.98 to 8.67), P=0.006 |
| Intercept | -18.24, P<0.05 | -17.41 (-32.62 to -2.19), P=0.029 |
| R-squared | 0.78 | 0.78 |
| *F* (2, 9) | 16.31, P<0.001 | 15.67, P=0.001 |
| ***Group means (higher vs. lower autism group)*** |  |  |
| Autism rate per 100,000 | 1,273.33 vs. 834.3 | 1,274 vs. 834 |
| BIV<sub>12</sub> | 5 vs. 1.25 | 5.00 vs. 1.25 |

Classical standard errors, N=12.
\* Coccia (2026a), Table 2 and text. Coccia (2026a) reported no confidence intervals for the regression coefficients, and reported P-values only as significance thresholds, apart from the values quoted in the text.
\*\* An *F* of 8.34 on (1, 10) degrees of freedom corresponds to P=0.016, consistent with the reproduction and not consistent with the P=0.05 stated in the text. A February 2026 preprint version of the study reports *F*=8.341, P=0.016 and b=0.143 (P=0.016) (Coccia, 2026c).
† Coverage from WUENIC 2020 (mean of DTPCV3 and MCV1; Pol3 is not in the WUENIC export); Coccia’s (2026a) coverage values are not reported.

### Rebuilding Coccia’s (2026a) Age-adjusted Vaccine Burden Index

I harvested national immunization schedules for 217 countries and territories (216 with routine doses whose ages could be parsed) from the WHO/UNICEF immunization schedule database (downloaded December 3, 2026). From each country’s most recent schedule year (mostly 2025), I retained routine doses; excluded products that are not part of a childhood series, such as the RSV monoclonal antibody, vitamin A, COVID-19 vaccines, and adolescent or adult products; and grouped alternative brands and combinations into product families and mapped each product to the diseases it targets. I converted ages to months, with birth (and any dose scheduled in the first week of life) equal to 0, ranges specified at their lower bound, and relative ages counted from the previous dose of the same product. Where a vaccine family had national schedule rows, I used them; otherwise, I used subnational rows.^2^

Because Coccia (2026a) did not state how he counted vaccines, doses and appointment ages, I made each choice explicit and crossed them in a grid of 1,536 counting rules (**Table S1**):

- Age window: doses before 12 months, or up to and including 12 months
- *V* : distinct diseases with diphtheria, tetanus and pertussis counted separately; distinct diseases with DTP counted as one; product families; or WHO product codes
- *D*: administrations (unique product family *×* age); WHO schedule rows; or antigen-doses, counted in two ways
- *AA*: the mean of distinct appointment ages, or the mean over administrations
- Inclusion: influenza, rotavirus and pneumococcal conjugate vaccine (PCV), each included or excluded
- Birth age: 0, 0.5 or 1 month assigned to birth doses in *AA*

For the primary counting rule in my analysis, I used what I believe to be the most literal reading of Coccia’s (2025a, 2026a) definition: doses before 12 months; *V* = distinct diseases; *D* = administrations; *AA* = mean of distinct appointment ages; all routine vaccines; birth = 0. I took the first 12 months of life to exclude doses given *at* the 12-month visit. Because the mean appointment ages Coccia (2026a) reports suggest that he included them (see also footnote 9), I also report results with the 12-month visit included. For each rule, I computed BIV_12_ for Coccia’s (2026a) 12 countries.

Following Coccia (2026a), I specified the outcome as the 2021 WPR autism rate per 100,000, which I extracted from the data embedded in the WPR web page (downloaded December 3, 2026). WPR identifies the GBD Collaborative Network as its source, so these should be understood as GBD 2021 estimates.^3^,^4^ For each counting rule, I compared the resulting index values with the recovered Figure 1 values in two ways: the root-mean-square difference in log BIV_12_; and a standardized distance between the regression estimates that the rule produces, using the recovered autism values, and the five estimates Coccia (2026a) reports (each difference divided by a scale of 0.02 for the elasticities, 0.1 for the intercept, and 0.05 for the R-squared values). I refer to the rule with the smallest distance as rule (a). I also used the arithmetic of the index itself. Since *V × D* = 12 *×* BIV_12_ *× AA*, each country’s recovered value implies a value of *V × D* for any given set of appointment ages, whatever the counting rule. For each country I compared these implied values with the values attainable under any rule.

### Statistical analysis

Again following Coccia (2026a), I fitted ordinary least squares regression models specifying the log autism rate as the dependent variable and log BIV_12_ as the exposure variable, first unadjusted and then adjusted for log coverage. For my analyses of fewer than 30 countries (including all analyses of Coccia’s [2026a] 12 countries), I used classical standard errors with t-based intervals, because HC1 standard errors are biased downward and anti-conservative in samples this small (MacKinnon and White, 1985; Long and Ervin, 2000; Imbens and Kolesár, 2016). In the unadjusted model fitted to Coccia’s (2026a) 12 countries, classical standard errors were larger than HC1 standard errors (0.049 vs. 0.043), and conclusions were unchanged with HC2 or HC3 standard errors. For my analyses of 30 or more countries, I used heteroskedasticity-robust (HC1) standard errors, with normal-based 95% confidence intervals.

Because GBD estimates autism prevalence for countries in the same region jointly, countries within a GBD region are not independent observations. For the all-country analyses and for subsamples spanning more than 10 GBD regions, I therefore also clustered standard errors on GBD region (CR1, with t-based intervals on G-1 degrees of freedom, where G is the number of regions). For the analyses in **Table 3** and for all countries outside the WHO European Region (**Table S5**) I checked the resulting P-values with a wild cluster restricted bootstrap (Webb weights; 9,999 replications) (Cameron et al., 2008; Cameron and Miller, 2015; Webb, 2023). I did not use clustered standard errors in subsamples spanning 10 or fewer GBD regions.

**Table 2.**
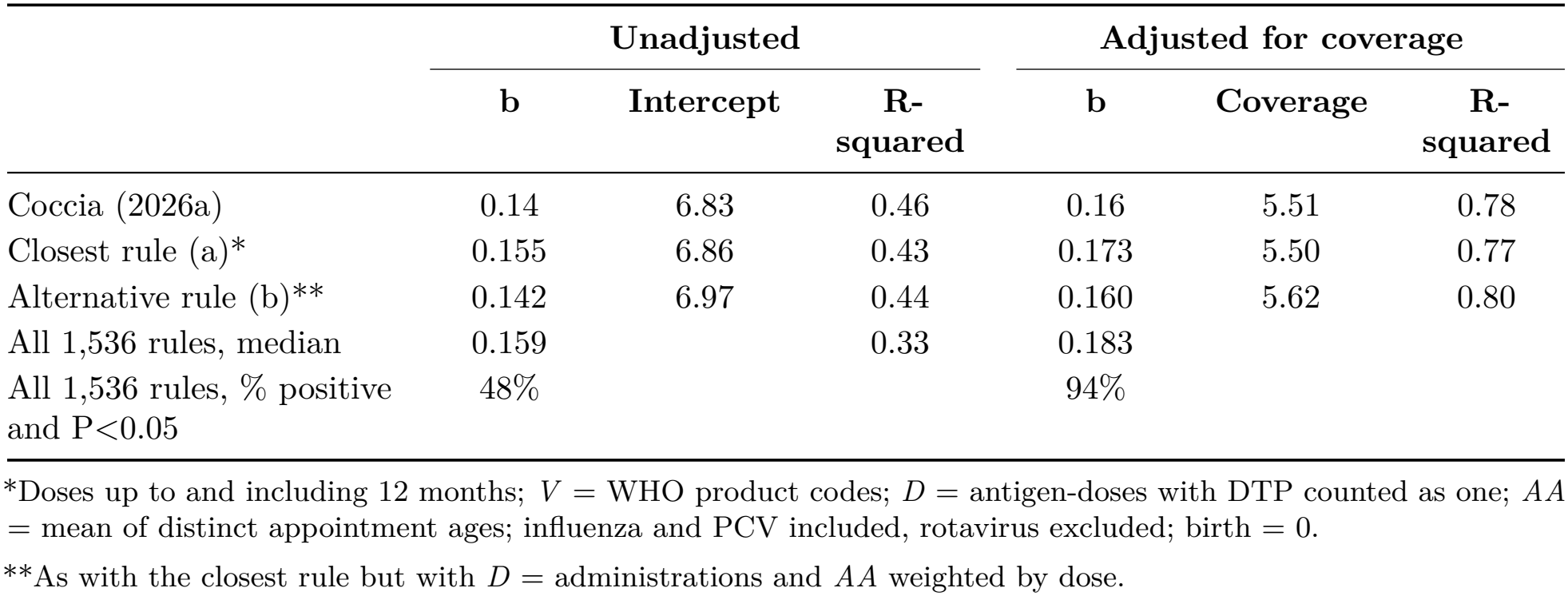
Counting rules compared with Coccia’s (2026a) published estimates.

|  | **Unadjusted** |  |  | **Adjusted for coverage** |  |  |
|  | **b** | **Intercept** | **R-squared** | **b** | **Coverage** | **R-squared** |
|---|---|---|---|---|---|---|
| Coccia (2026a) | 0.14 | 6.83 | 0.46 | 0.16 | 5.51 | 0.78 |
| Closest rule (a)* | 0.155 | 6.86 | 0.43 | 0.173 | 5.50 | 0.77 |
| Alternative rule (b)** | 0.142 | 6.97 | 0.44 | 0.160 | 5.62 | 0.80 |
| All 1,536 rules, median | 0.159 |  | 0.33 | 0.183 |  |  |
| All 1,536 rules, % positive and P<0.05 | 48% |  |  | 94% |  |  |

\*Doses up to and including 12 months; *V* = WHO product codes; *D* = antigen-doses with DTP counted as one; *AA* = mean of distinct appointment ages; influenza and PCV included, rotavirus excluded; birth = 0.
\*\*As with the closest rule but with *D* = administrations and *AA* weighted by dose.

**Table 3.** Elasticity of autism rate with respect to BIV_12_ (adjusted for coverage unless otherwise stated), in different samples of countries.

| **Sample and model** | **N** | **b** | **95% CI (HC1)** | **P-value** | **95% CI clus-tered on GBD region** | **P-value, clus-tered** |
|---|---|---|---|---|---|---|
| Coccia’s (2026a) 12 countries, current WPR values* | 12 | 0.211 | 0.042 to 0.381 | 0.020 | — | — |
| All countries, unadjusted | 195 | 0.035 | -0.022 to 0.091 | 0.23 | -0.126 to 0.195 | 0.66 |
| All countries | 195 | 0.031 | -0.027 to 0.090 | 0.30 | -0.124 to 0.187 | 0.68 |
| All countries, index including 12-month doses | 195 | 0.068 | 0.004 to 0.132 | 0.038 | -0.095 to 0.232 | 0.40 |
| OECD | 38 | 0.118 | 0.006 to 0.229 | 0.038 | — | — |
| OECD excluding Japan and South Korea | 36 | 0.067 | -0.030 to 0.163 | 0.17 | — | — |
| OECD + high-income Asia Pacific indicator | 38 | 0.062 | -0.032 to 0.155 | 0.19 | — | — |
| Non-OECD | 157 | 0.073 | -0.009 to 0.155 | 0.082 | -0.112 to 0.258 | 0.42 |
| GDP per capita > \$30,000 | 54 | 0.083 | -0.022 to 0.187 | 0.12 | — | — |

HC1 standard errors except for Coccia’s (2026a) 12 countries (classical). Clustered: standard errors clustered on GBD region (CR1; 21 regions, 19 for non-OECD countries), with t-based intervals; wild cluster bootstrap P-values were 0.69, 0.71, 0.46 and 0.47 for the four clustered rows. —: not estimated (12 countries, or subsamples spanning 10 or fewer GBD regions). Primary counting rule.
\* With the unadjusted model: 0.183 (95% CI -0.030 to 0.397; P=0.085).

Using the primary counting rule, I fitted to the full dataset the unadjusted regression model and the model adjusting for coverage. This “all countries” sample included every country with a BIV_12_ value, an autism estimate, and a coverage estimate (N=195). I then refitted the adjusted model to five subsamples: OECD members; OECD members excluding Japan and South Korea; OECD members, with an indicator for the GBD high-income Asia Pacific region; non-OECD countries; and countries with a gross domestic product (GDP) per capita above $30,000. I also fitted the adjusted model to all countries under an alternative index that also counts doses given *at* the 12-month visit (which is the window Coccia [2026a] may have used; see footnote 9). To show how much the counting rule matters relative to the choice of countries, I fitted both the unadjusted and adjusted regression models under all 1,536 rules in four samples: Coccia’s (2026a) 12 countries with the recovered autism values, Coccia’s (2026a) 12 countries with current WPR values, the 38 OECD members, and all countries. This gave 12,288 analyses in total (Steegen et al., 2016; Simonsohn et al., 2020).

I fixed the counting rule at rule (a), i.e., the rule whose estimates came closest to the estimates reported in Coccia (2026a). I then fitted the coverage-adjusted regression model to data from 3,084 sets of countries, using current WPR values throughout. Because rule (a) was chosen to fit Coccia’s (2026a) 12 countries, comparing them with other sets under the same rule may make them look more unusual than they are, so I also repeated the random-set comparison under the primary counting rule. There were four kinds of set:

- 25 “named” groupings: income groups, OECD, EU27, G20, WHO regions, GDP-per-capita bands, and all countries except one WHO region
- 55 “extreme groups” designs: following Coccia (2026a), I took the *k* countries with the highest and the *k* countries with the lowest autism estimates (*k* = 3 to 10) from each of seven pools of countries.^5^ Of note, because Coccia’s (2026a) 12 countries are not the top 6 and bottom 6 of any of these pools on current WPR values, this design reconstructs his approach rather than his exact sample
- 3,000 random sets of 12: I drew 1,000 from all countries, 1,000 from high-income countries and 1,000 from OECD members
- 4 searched sets of 12: these were chosen by local search, swapping one country at a time, to maximize or minimize the *t* statistic within OECD or high-income countries

I computed the share of between-country variance in log autism rate explained by GBD region (21 regions) and by WHO region (6 regions) as the R-squared derived from a one-way regression. I also computed the share of variance in log BIV_12_ explained by each, and the correlation between the regional means of log BIV_12_ and log autism rate. I then refitted the main regression model with GBD-region fixed effects: across all countries (under the primary counting rule and under rule [a]), with the index including 12-month doses, among non-OECD countries, among Coccia’s (2026a) 12 countries using the recovered values, and in the four groupings defined by WHO region in **Table S5**. I also refitted the all-country model with WHO-region fixed effects. Among Coccia’s (2026a) 12 countries, I repeated the fixed-effects analysis with the index values for Denmark and Norway recounted (see footnote 10) and with both countries excluded.

To probe how robust Coccia’s (2026a) published estimate might appear in a conventional sensitivity analysis, I applied the omitted-variable-bias framework of Cinelli and Hazlett (2020) to Coccia’s (2026a) two models, using the recovered values. I computed two summary statistics:

- the partial R-squared of the index with the outcome; and
- the robustness value (RV): the share of the remaining variance in both the index and the outcome that a confounder would have to explain to bring the estimate to zero, or to make it not statistically significant at *α*=0.05.

GBD region is observed, so I used it as a benchmark.^6^ I computed its partial R-squared with the index (given coverage) and with the outcome (given the index and coverage), and then computed the largest bias a confounder of that strength could produce. Because region is included in the regression model as three indicator variables, this is a bound rather than a point estimate. I compared it with the estimate actually obtained by adjusting for region.

All analyses were conducted in R 4.6.1.

## Results

### Reproducing the published estimates

The recovered values reproduced every regression statistic Coccia (2026a) reported about Figure 1 in his article (**Table 1**; **Tables S2** and **S3**). I was also able to reproduce the group-level descriptive statistics reported in the October 2025 preprint (Coccia, 2025a), the elasticity and *F* statistic reported in the February 2026 preprint (Coccia, 2026c), and the mean index value of 5.8 that Coccia (2026a) reported for Japan and South Korea (recovered values, 5.81). Coccia (2026a) reported r=0.85 both for the correlation between the index and autism rate and for the partial correlation controlling for vaccination coverage.^7^ The recovered values reproduce the partial correlation (0.87 on the original scale and 0.84 on the log scale), but they give a bivariate correlation of 0.79 on the original scale and 0.67 on the log scale.

Coccia (2026a) reported no confidence intervals for his regression coefficients. Adding WUENIC 2020 coverage to the regression model yielded statistics that correspond closely to those reported in Coccia (2026a): my elasticity of 0.155 (95% CI 0.079 to 0.231; P=0.001) closely matches his elasticity of 0.16 (P=0.001), my coverage coefficient of 5.32 closely matches his coverage coefficient of 5.51, and my R-squared of 0.78 is equal to his R-squared of 0.78. Mean WUENIC coverage was 94.9% in the higher-autism group and 94.4% in the lower-autism group, also closely matching the 95.0% and 94.5% reported in Coccia (2026a). The remaining small differences most likely reflect the coverage data: Coccia (2026a) did not report his coverage values, and he defined coverage as the 2020 average of DTP3, MCV1 and Pol3 coverage, taken from WPR (Coccia, 2025a, 2026a), whereas the WUENIC export I used does not include Pol3. Coccia’s (2026a) reported *F* statistic for the unadjusted model implies P=0.016, which matches my reproduction.^8^ Given the close approximation of my reproduction to Coccia’s (2026a) published estimates, I proceeded with the analyses below.

### Rebuilding the index

None of my 1,536 counting rules reproduced the per-country index values in Coccia (2026a).^9^,^10^ The best-matching one, which excludes PCV (**Table S4**), had a root-mean-square error of 0.50 in log BIV_12_, a typical error of about 65%. Individual countries were off by factors ranging from 0.44 to 3.0. Some rules came close to the published regression estimates (**Table 2**). The closest of these, rule (a), yielded an unadjusted elasticity of 0.155 with an intercept of 6.86 and R-squared=0.43, and a coverage-adjusted elasticity of 0.173 with R-squared=0.77. Several other rules came almost as close; rule (a) remained the closest under only 4 of 10 alternative weightings of the distance (halving or doubling the scale for each of the five estimates in turn). For these reasons, I accepted rule (a) as just one of a set of similar rules rather than definitively as the rule Coccia (2026a) used. However, even this rule disagreed substantially with individual countries: it gave Japan a value of 2.44 (vs. 4.85 in Coccia’s [2026a] Figure 1), and Sweden a value of 0.38 (vs. 1.63 in Coccia’s [2026a] Figure 1).

Across all 1,536 counting rules, when the unadjusted regression model was fitted to data on Coccia’s (2026a) 12 countries, the elasticity was positive every time (median 0.159) and statistically significant at P<0.05 under 48% of the counting rules. When adjusted for coverage, the elasticity was statistically significant under 94% of rules. Thus, when estimation is restricted to Coccia’s (2026a) 12 countries, almost any way of counting gives a coverage-adjusted result consistent with what he reported.

### Fitting the model to data on all countries

When I fitted the coverage-adjusted regression model to data on all 195 countries, there was no statistically significant association (**Table 3** and **Figure 1**). The estimated elasticity was 0.031 (95% CI −0.027 to 0.090; P=0.30). Because countries in the same GBD region are not independent, the confidence interval was considerably wider with standard errors clustered on GBD region (−0.124 to 0.187; P=0.68; wild cluster bootstrap P=0.71). The estimate was also small in magnitude and not statistically significant when the model was fitted to the subsample of non-OECD countries (0.073; P=0.082) and to the subsample of countries with GDP per capita above $30,000 (0.083; P=0.12). In the subsample of 38 OECD countries there was a positive and statistically significant association (0.118; 95% CI 0.006 to 0.229; P=0.038) that was dependent on the inclusion of Japan and South Korea. Without them, the estimate fell to 0.067 (P=0.17). With an indicator for the GBD high-income Asia Pacific region, it fell to 0.062 (P=0.19).

Counting doses given at the 12-month visit gave a small positive association that was statistically significant with HC1 standard errors (0.068; 95% CI 0.004 to 0.132; P=0.038). This estimate was less than half of Coccia’s (2026a) in magnitude, was not statistically significant with standard errors clustered on GBD region (P=0.40; **Table 3**), and fell to 0.008 (95% CI −0.020 to 0.037) with GBD-region fixed effects. Among non-OECD countries, however, the estimate with GBD-region fixed effects was small and statistically significant with HC1 standard errors (0.043; 95% CI 0.012 to 0.075; P=0.007), but not statistically significant with standard errors clustered on GBD region (P=0.067).

The same contrast held regardless of the counting rule. The coverage-adjusted elasticity was positive and statistically significant under 94% of the 1,536 rules in Coccia’s (2026a) 12 countries with the recovered values, and under 97% of the 1,536 rules with current WPR values. In the OECD, the coverage-adjusted elasticity was positive and statistically significant under 25% of the rules. When all countries were considered, however, the estimate was positive and statistically significant under only 4% of the rules (median elasticity 0.008; **Figure S1**). This share depended on the age window: the estimate was positive and statistically significant under 0.9% of rules that counted doses given before 12 months, and under 6.5% of rules that also counted 12-month doses. Among the latter, 26% of the rules that counted both PCV and rotavirus vaccine gave a positive and statistically significant association, with a maximum elasticity of 0.110.

### Choosing which countries to include in the sample

With the counting rule fixed at rule (a)—the one that generated estimates closest to Coccia’s (2026a) published estimates—and using current WPR values, Coccia’s (2026a) 12 countries gave an elasticity of 0.155 (95% CI 0.067 to 0.244; P=0.003), which coincides with the coverage-adjusted estimate from the recovered values (**Table 1**). Few other sets of countries gave a similar result (**Table 4** and **Figure 2**).

**Figure 2.**
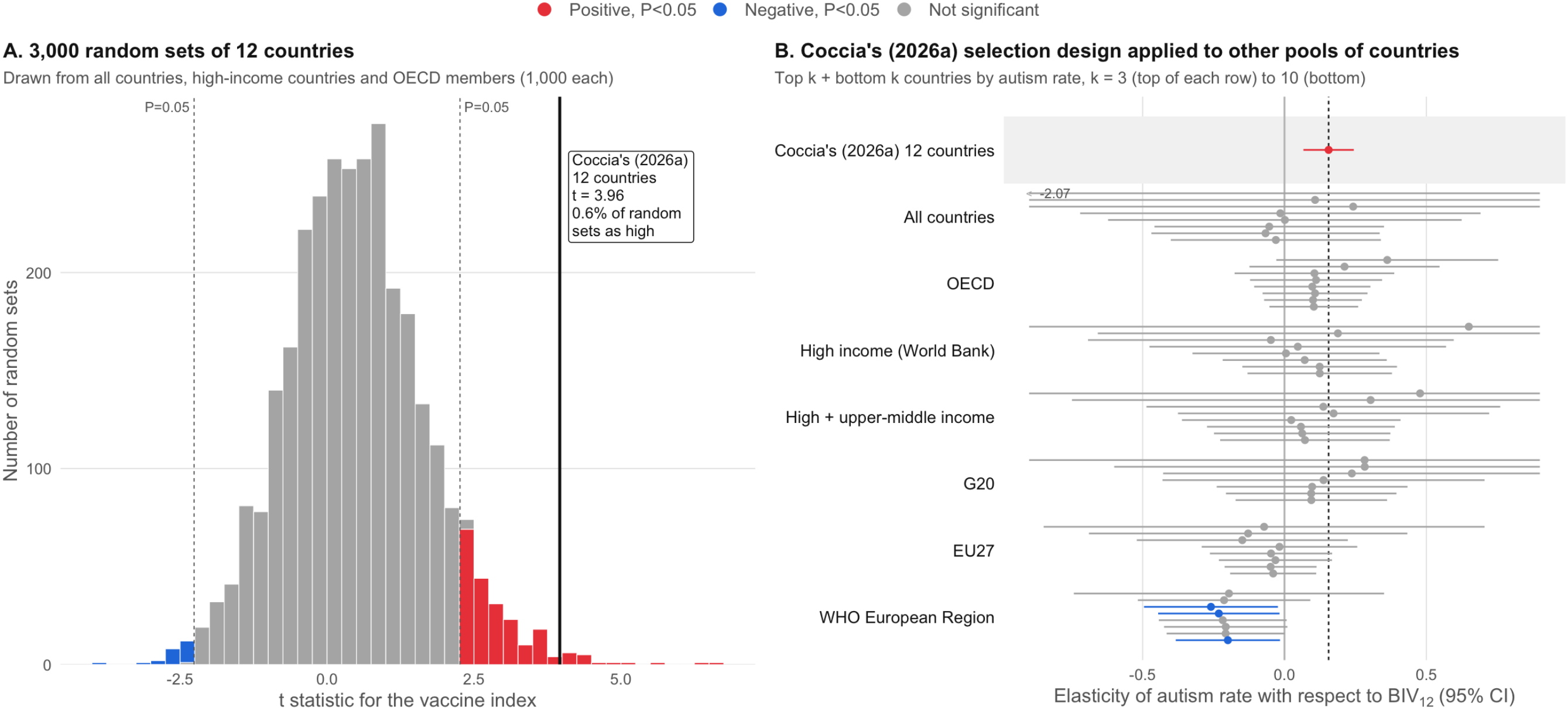
Statistical significance of Coccia’s (2026a) choice of 12 countries compared with other pools Panel A. *t* statistics for the estimated elasticities in 3,000 random sets of 12 countries. Dashed lines mark P=0.05. The solid line marks the *t* statistic estimated in Coccia’s (2026a) 12 countries under counting rule (a) with current WPR values (*t*=3.96). Panel B. Coccia’s (2026a) extreme-groups design, the *k* countries with the highest and the *k* with the lowest autism estimates, applied to seven pools of countries for *k* = 3 to 10, with Coccia’s (2026a) 12 countries (counting rule (a), current WPR values) at the top. Points denote the estimated elasticities. Lines denote the 95% confidence intervals. The dashed line marks the estimate for Coccia’s (2026a) 12 countries under counting rule (a) with current WPR values (0.155), not his published 0.16. One estimate beyond the axis is labeled at the edge. All 3,084 country sets are shown in **Figure S2**.

**Table 4.**
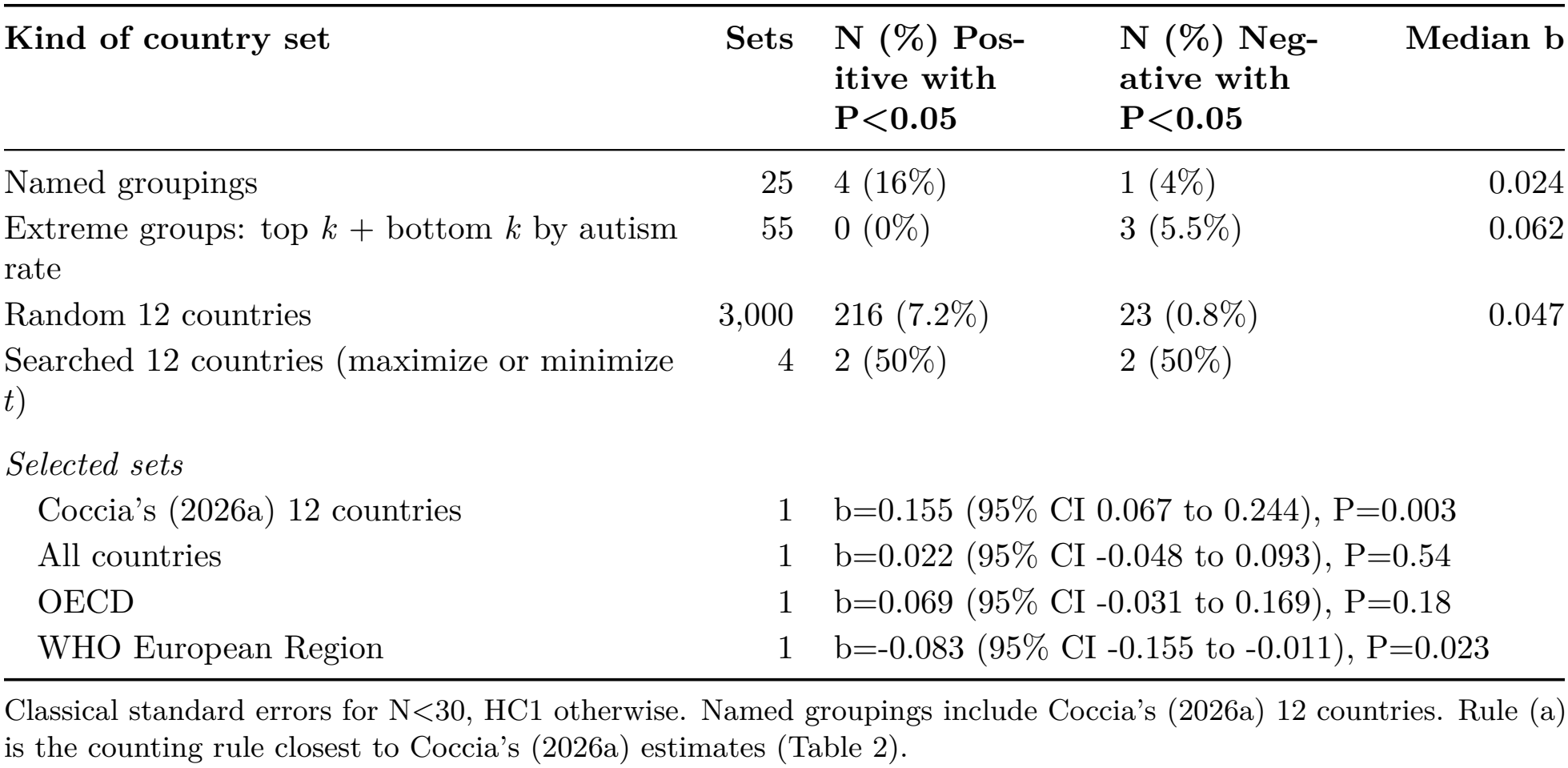
Elasticity of autism rate with respect to BIV_12_ (adjusted for coverage) in 3,084 sets of countries (counting rule (a); current WPR values)

| **Kind of country set** | **Sets** | **N (%) Pos-itive with P<0.05** | **N (%) Neg-ative with P<0.05** | **Median b** |
|---|---|---|---|---|
| Named groupings | 25 | 4 (16%) | 1 (4%) | 0.024 |
| Extreme groups: top *k* + bottom *k* by autism rate | 55 | 0 (0%) | 3 (5.5%) | 0.062 |
| Random 12 countries | 3,000 | 216 (7.2%) | 23 (0.8%) | 0.047 |
| Searched 12 countries (maximize or minimize *t*) | 4 | 2 (50%) | 2 (50%) |  |
| *Selected sets* |  |  |  |  |
| Coccia’s (2026a) 12 countries | 1 | b=0.155 (95% CI 0.067 to 0.244), P=0.003 |  |  |
| All countries | 1 | b=0.022 (95% CI -0.048 to 0.093), P=0.54 |  |  |
| OECD | 1 | b=0.069 (95% CI -0.031 to 0.169), P=0.18 |  |  |
| WHO European Region | 1 | b=-0.083 (95% CI -0.155 to -0.011), P=0.023 |  |  |

Classical standard errors for N<30, HC1 otherwise. Named groupings include Coccia’s (2026a) 12 countries. Rule (a) is the counting rule closest to Coccia’s (2026a) estimates (Table 2).

Of 3,000 random sets of 12 countries, only 7.2% yielded a positive association at P<0.05 and 0.8% yielded a negative association at P<0.05 (**Figure 2**, Panel A). By pool, 6.6% of sets drawn from all countries were positive and statistically significant, as were 3.0% of sets drawn from high-income countries and 12.0% from OECD members. An elasticity as large as the one Coccia (2026a) reported was not rare in itself: 17% of random sets produced an elasticity of 0.155 or more. But only 0.6% had a *t* statistic as large as that corresponding to what Coccia’s (2026a) 12 countries produced (*t*=3.96). Because rule (a) was chosen to fit Coccia’s (2026a) 12 countries, this comparison is biased toward making them look unusual. Under the primary counting rule, Coccia’s (2026a) 12 countries gave an estimated elasticity of 0.211 (*t*=2.82), and 3.3% of random sets had a *t* statistic at least as large. Besides Coccia’s (2026a) 12 countries, three of the other 24 named groupings gave a positive association at P<0.05: the WHO Region of the Americas (0.342; N=35), all countries outside the WHO European Region (0.225; N=142), and the WHO African Region (0.159; N=47) (**Table S5**). Within the WHO European Region, the estimated association was negative and statistically significant (−0.083; 95% CI −0.155 to −0.011; N=53). With standard errors clustered on GBD region, the association among countries outside the WHO European Region remained statistically significant (P=0.005; wild cluster bootstrap P=0.016); the single WHO regions span only five or six GBD regions each, too few for clustered standard errors. With GBD-region fixed effects, the estimates were −0.010 (95% CI −0.071 to 0.050; P=0.74) in the WHO Region of the Americas, 0.048 (95% CI −0.010 to 0.106; P=0.11; clustered P=0.22) among countries outside the WHO European Region, and −0.025 (95% CI −0.076 to 0.025; P=0.33) in the WHO European Region. In the WHO African Region, by contrast, a positive association remained with GBD-region fixed effects (0.069; 95% CI 0.016 to 0.122; P=0.010), less than half of Coccia’s (2026a) estimate. Under rule (a), the estimate across all countries was 0.022 (P=0.54), and in the OECD it was 0.069 (P=0.18).

None of the 55 applications of Coccia’s (2026a) own extreme-groups design yielded a positive association at P<0.05 (**Figure 2**, Panel B), including the 41 designs with at least 10 countries (*k ≥* 5), whose intervals are narrower than those of the smallest designs. Most of these 41 estimates were positive (24, or 59%; median 0.047), but only 3 (7%) were as large as 0.155; in the OECD pool, the six designs gave elasticities of 0.098 to 0.111. Three produced a negative association, all within the WHO European Region (**Table S5**). Under the primary counting rule, applied to OECD members, the six highest-autism countries (United States, Sweden, Canada, Iceland, South Korea, Japan) and the six lowest-autism countries (Slovakia, Hungary, Czechia, Poland, Türkiye, Slovenia) gave an elasticity of 0.213 (P=0.11). By searching which 12 countries to include, the elasticity could be made as large as 0.378 or as small as −0.433, both with P<0.001 (**Table S6**). Coccia’s (2026a) choice of countries is therefore statistically unusual: his published result arose in only a small minority of ways one could choose the 12 countries for inclusion.^11^

### Confounding by GBD modeling region

Across the 195 countries in the analysis, GBD region explained 90% of the between-country variance in log autism rate (R-squared=0.904); WHO region explained 24% (R-squared=0.235). Within GBD regions, country estimates varied little. In Western Europe, for example, all 24 countries had modeled autism rates between 701 and 1,023 per 100,000. The four highest estimates in the world based on the WPR belong to Brunei (1,621), Singapore (1,361), Japan (1,308) and South Korea (1,262), which together comprise the GBD high-income Asia Pacific region. Three of these countries are in Coccia’s (2026a) higher-autism group. Coccia’s (2026a) 12 countries fall into only four GBD regions (**Table 5**).

**Table 5.** Coccia’s (2026a) 12 countries by GBD region (values recovered from his Figure 1)

| **GBD region** | **Countries** | **Mean autism rate per 100,000** | **Mean BIV<sub>12</sub>** |
|---|---|---|---|
| High-income Asia Pacific | Singapore, Japan, South Korea | 1,454 | 5.27 |
| Australasia | Australia | 1,161 | 4.62 |
| High-income North Amer-ica | Canada, United States | 1,060 | 4.79 |
| Western Europe | Sweden, Italy, Denmark, Norway, Fin-land, United Kingdom | 834 | 1.25 |

The exposure also varied by region. Across the 195 countries in the analysis, GBD region explained 52% of the variance in log BIV_12_ under the primary counting rule (and WHO region explained 36%). Across the 21 regions, however, the regional means of the index and of autism were uncorrelated (*r* =0.03). Among Coccia’s (2026a) 12 countries, by contrast, GBD region explained 59% of the variance in the recovered index values and 90% of the variance in the recovered autism values, because the four represented regions line up on both variables: Western Europe had the lowest mean BIV_12_ (1.25) and the lowest mean autism rate, while high-income Asia Pacific had the highest values of both. Region is therefore an unmeasured confounder not because regions with intensive vaccine schedules have higher autism rates in general but because of which regions the 12 countries come from—i.e., because of how the 12 countries were selected.

Comparing countries only within the same GBD regions reduced the association to close to zero (**Table 6**). In Coccia’s (2026a) sample of 12 countries, using the recovered values, GBD-region fixed effects reduced the unadjusted elasticity from 0.143 to 0.004 (95% CI −0.088 to 0.097; P=0.91), and the coverage-adjusted elasticity from 0.155 to 0.037 (95% CI −0.061 to 0.136; P=0.39). Both confidence intervals exclude Coccia’s (2026a) published estimates.^12^ With the recovered values, the within-region estimates are driven principally by contrasts inside three regions (Western Europe, 6 countries; high-income Asia Pacific, 3 countries; high-income North America, 2 countries), with 7 residual degrees of freedom (6 in the adjusted model). The loss of statistical significance was not simply due to the extra parameters required to estimate the fixed effects: rather than widening the confidence intervals around a similar estimate, the fixed effects moved the point estimates toward zero. In the unadjusted model the confidence interval actually narrowed, while in the adjusted model it widened by about 30% (and the point estimate fell by about three-quarters). These within-region comparisons are nonetheless driven by few countries and cannot rule out a modest effect size.^13^ What the fixed-effects analysis shows is that the association among Coccia’s (2026a) 12 countries comes from the contrast between regions, not from differences in schedules among countries in the same region. Across all 195 countries, GBD-region fixed effects reduced the coverage-adjusted elasticity from 0.031 to 0.015 (95% CI −0.010 to 0.041; P=0.24; P=0.39 with standard errors clustered on GBD region) under the primary counting rule, and from 0.022 to 0.001 (95% CI −0.038 to 0.039; P=0.97; clustered P=0.97) under rule (a).

**Table 6.** Elasticity of autism rate with respect to BIV_12_, with and without GBD-region fixed effects (values recovered from Coccia’s [2026a] Figure 1 for his 12 countries; current WPR values for all countries)

| **Sample** | **Model** | **N** | **Without region terms** | **With GBD-region fixed effects** |
|---|---|---|---|---|
| Coccia’s (2026a) 12 countries, recovered values | Unadjusted | 12 | b=0.143 (95% CI 0.033 to 0.253), P=0.016 | b=0.004 (95% CI -0.088 to 0.097), P=0.91 |
|  | Coverage-adjusted | 12 | b=0.155 (95% CI 0.079 to 0.231), P=0.001 | b=0.037 (95% CI -0.061 to 0.136), P=0.39 |
| Coccia’s (2026a) 12 countries, Denmark and Norway recounted* | Unadjusted | 12 | b=0.222 (95% CI 0.078 to 0.366), P=0.006 | b=-0.008 (95% CI -0.169 to 0.153), P=0.91 |
|  | Coverage-adjusted | 12 | b=0.217 (95% CI 0.107 to 0.328), P=0.002 | b=0.015 (95% CI -0.150 to 0.179), P=0.83 |
| Coccia’s (2026a) 12 countries, Denmark and Norway excluded | Unadjusted | 10 | b=0.326 (95% CI 0.121 to 0.532), P=0.006 | b=0.051 (95% CI -0.265 to 0.367), P=0.70 |
|  | Coverage-adjusted | 10 | b=0.256 (95% CI 0.107 to 0.405), P=0.005 | b=0.013 (95% CI -0.247 to 0.272), P=0.90 |
| All countries, primary counting rule | Coverage-adjusted | 195 | b=0.031 (95% CI -0.027 to 0.090), P=0.30 | b=0.015 (95% CI -0.010 to 0.041), P=0.24 |
| All countries, counting rule (a)** | Coverage-adjusted | 195 | b=0.022 (95% CI -0.048 to 0.093), P=0.54 | b=0.001 (95% CI -0.038 to 0.039), P=0.97 |

Classical standard errors for Coccia’s (2026a) 12 countries; HC1 for all countries. With standard errors clustered on GBD region (21 regions), the all-country estimates with GBD-region fixed effects had P=0.39 (primary counting rule) and P=0.97 (counting rule (a)).
\* Index values for Denmark and Norway recounted with PCV (and, for Norway, rotavirus vaccine and the 6-week visit): 0.45 and 1.00 (footnote 10).
\*\* Counting rule (a); current WPR 2021 values. With WHO-region fixed effects instead, b=-0.002 (95% CI -0.080 to 0.076).

### Sensitivity analysis

By conventional standards, a sensitivity analysis would have rated Coccia’s (2026a) published estimate as robust (**Table S7** and **Figure S3**). In the coverage-adjusted model, the robustness value was 0.76, meaning that an omitted confounder would have to explain 76% of the remaining variance in both the index and autism rates to bring the estimate to zero (or 51% to make it not statistically significant). Values this large would conventionally be read as reassuring. Yet GBD region, a measurable variable that Coccia (2026a) did not include in his regression model, explains 69% of the remaining variance in the index and 70% of the remaining variance in autism rates. This is more than enough to make the estimate not statistically significant and close to the strength needed to bring it to zero. The bound for a confounder as strong as region (0.031) is close to the estimate actually obtained by including GBD-region fixed effects (0.037). However, that agreement is largely by construction, because the bound is computed from region’s own partial R-squared values. The point is that reassuring robustness values can be approached or exceeded by a variable that is readily observed, and that with only 12 observations these values are themselves imprecise.

## Discussion

In this reproduction and reanalysis of Coccia (2026a), I first show that I can reproduce, to a very close approximation, his published estimates using the data visualized in his own figure. I then show that his central finding results principally from how the 12 countries were selected.

The putative association between vaccine schedule intensity and autism rates does not generalize to the 195 countries with data. Among random sets of 12 countries, an elasticity as large as Coccia’s (2026a) estimate is not unusual, but recovering an estimate with as large a t statistic as his would be a rare occurrence. Further, his extreme-groups design (i.e., selecting the countries with the highest and lowest autism rates) gives no statistically significant positive result when applied to any other pool of countries, and its estimates in other pools are mostly well below his. And when the analysis is expanded to all 195 countries with data, the estimated association is close to zero. Small positive associations appeared in some analyses, but none of those for which I could cluster standard errors on GBD region remained statistically significant. The association also differed in sign between regions: it was positive and statistically significant in the WHO Region of the Americas and among all countries outside the WHO European Region, and negative within the WHO European Region. With GBD-region fixed effects, none of these three associations remained statistically significant, and all three moved toward zero. A pooled estimate close to zero can therefore average over associations of opposite sign that arise between regions, which suggests that between-region differences, rather than vaccine schedules, were the principal drivers of these estimates. The exception was the WHO African Region, where a small positive association (0.069) remained with GBD-region fixed effects; it was the only one of the four WHO-region groupings in which an association remained, and it was less than half of Coccia’s (2026a) estimate. Coccia argued, in a recently published interview, that expanding the sample would “introduce much more noise” (McMurray, 2026). But the estimates were about half of Coccia’s (2026a), and not statistically significant, even among comparable high-income countries: 0.083 among countries with GDP per capita above $30,000, and 0.067 among OECD members other than Japan and South Korea. Moreover, because the modeled autism prevalence estimates are largely shared within GBD regions, Coccia’s (2026a) 12 countries effectively provide the information of four regions rather than of 12 independent countries.

The flaws of the extreme-groups design result from the fact that selecting countries at the extremes of the outcome amplifies whatever contrast separates them (Heckman, 1979; Geddes, 1990; Hernán et al., 2004), and the contrast that separates the countries with the highest and lowest autism estimates is mainly regional: GBD region explains 90% of the variance in the estimates. Coccia’s (2026a) selection of countries effectively generated a comparison of GBD regions rather than of vaccine schedules. His higher-autism group comes from three GBD regions (high-income Asia Pacific, high-income North America, and Australasia), and his lower-autism group comes entirely from Western Europe. Vaccine schedules also differ systematically between these regions, so the selected contrast is confounded with region by construction. Across all 21 regions, by contrast, the regional means of the index and of autism were uncorrelated, which is why the association did not manifest across all countries. For the same reason, the extreme-groups design did not produce a positive association in other pools: there, the countries at the two ends of the autism ranking presumably do not come from regions whose schedules differ in the same direction. In regression models with GBD-region fixed effects—in which countries are compared only with others in the same GBD region—the putative association is reduced to close to zero among Coccia’s (2026a) 12 countries (although the within-region estimates are imprecise once the index values for Denmark and Norway are corrected), and it remains close to zero across all countries. Any regional differences in diagnostic practices, service access, or GBD modeling inputs are therefore indistinguishable from an apparent vaccine schedule effect. Adjusting for coverage—which varies little among these countries—cannot address this problem. Consistent with this claim, the coverage coefficient in the adjusted model (5.51; 5.32 in my reproduction) implies that a 1% difference in coverage, over a range of 91% to 98%, is associated with a 5% difference in autism prevalence, which is implausible; yet adjusting for coverage is what raised the t statistic for the index from 2.89 to 4.62 (**Table S7**). A conventional sensitivity analysis (Cinelli and Hazlett, 2020) indicates that a strong confounder would be needed to overturn Coccia’s (2026a) central findings. But his design lines the exposure up with an observable confounder (GBD region) of about that strength.

I should emphasize again that I could not generate an exact reconstruction of Coccia’s (2026a) exposure index. The published article does not specify how vaccines, doses or appointment ages were counted, nor does it provide the per-country values.^14^ Using 1,536 reasonable counting rules, I could not reproduce Coccia’s (2026a) per-country values, and the values for Denmark and Norway could be reached only by leaving out at least one vaccine that both countries routinely give. Even if I could generate an exact reproduction of Coccia’s (2026a) exposure index, there is a conceptual problem with comparing 2025 vaccination schedules with autism prevalence estimated for 2021 across all ages. The vaccination *schedules* do not provide information about the vaccinations that children *actually received*. And even if they did, most people counted in the all-ages prevalence estimates were infants under earlier schedules, many of them decades earlier.

Interpretation of my findings is subject to several limitations. First, my coding of WHO vaccination schedules is simply one reasonable construal among several, which is why I systematically varied it. Coccia’s (2026a) schedule sources, contained in the supplementary information, included regional and professional-society calendars as well as national programs, so some country-level differences from my coding are expected. My coding of Canada, whose schedule is set by the provinces, is a union across provinces and probably overstates the number of vaccines and doses in a typical province (footnote 2). Second, I recovered data by digitizing Coccia’s (2026a) Figure 1. Any discrepancies could easily be resolved with data sharing. That said, the recovered values reproduce every regression statistic reported for the figure, the elasticity and *F* statistic reported in a February 2026 preprint (Coccia, 2026c), and the group means and standard deviations of BIV_12_ and autism rate reported in Coccia’s (2025a) preprint, which leaves little room for error. Third, while I used the same outcome source as Coccia (2026a) so as to maintain an apples-to-apples comparison, WPR draws its data from the GBD and therefore does not account for uncertainty in the all-age modeled prevalence estimates. Because GBD region explains 90% of the variance in these estimates, much of the remaining within-region variation reflects GBD’s modeling rather than country-level data. This feature of the data places constraints on my within-region analyses: a within-region estimate close to zero means that the estimates contain no evidence of an association, not that an association has been ruled out. Fourth, my reanalysis is itself ecological, and the all-country estimates depend on how dependence among countries in the same GBD region is handled: confidence intervals with standard errors clustered on GBD region were 2.5 to 2.8 times as wide as those with HC1 standard errors. The within-region estimates for single WHO regions rely on only five or six GBD regions each and use HC1 standard errors. Fifth, I chose the counting rule in the country-selection analysis because it came closest to Coccia’s (2026a) estimates in his 12 countries, which tends to make those countries look unusual. Under the primary counting rule, the comparison was less extreme (3.3% rather than 0.6% of random sets had a *t* statistic as large), and the OECD extreme-groups design was not statistically significant under either rule. Sixth, the index values for Denmark and Norway that Coccia (2026a) used appeared to omit at least one routinely given vaccine (footnote 10), and the within-region estimates are imprecise once they are corrected.

## Data Availability

All data produced in the present study are available upon reasonable request to the authors.

## Conclusion

I reproduced Coccia’s (2026a) published association between infant vaccine schedule intensity and autism prevalence, using data reported in the article. In my reanalyses, I found that his estimates were not robust to the choice of countries and were close to zero once all countries with data were included. Selecting countries at the extremes of the autism distribution in effect compared GBD regions rather than vaccine schedules; within regions, the association was close to zero among Coccia’s (2026a) 12 countries and across all countries. In my opinion, my reanalyses undermine confidence in the reliability of Coccia’s (2026a) findings.

## Supplementary material

Supplementary Tables S1-S7 and Figures S1-S3 are in the separate supplementary appendix.

## Footnotes

^1^I contacted Coccia by email to request additional detail about his counting rules. He replied: “The manuscript and supporting documents describe the methodology and provide the information needed to replicate the analysis. If you believe that any element is unclear, please identify it specifically so that I can respond appropriately” (personal communication, December 4, 2026). I replied with further detail about why I believed certain elements were unclear but have not received a response as of the time of this writing.

^2^Canada’s schedule is largely provincial, so its coding is a union across provinces.

^3^The GBD numbers are all-age (i.e., not just children) model estimates, not counts of diagnosed people. GBD pools prevalence studies using Bayesian meta-regression, following a hierarchy of super-region, region and country. For countries that have few or no studies, their estimates are drawn toward the estimates for their regions and super-regions. The version of the WPR page from which Coccia’s (2026a) values were taken (archived by the Internet Archive from September 2025 to March 2026) did not report GBD’s uncertainty intervals; the current version does.

^4^I noted some internal errors in the WPR data. On the same page, the median female autism rate across countries is listed as 97,000 per 100,000, which is an implausible estimate. The page’s values have also changed since the original study: the current 2021 values do not match Coccia’s (2026a) Figure 1. For example, Sweden (1,010 per 100,000), in Coccia’s (2026a) lower-autism group, now exceeds the United States (956) and Australia (942), both in its higher-autism group. For this reason, my reproduction and the within-region analysis of the 12 countries use the values recovered from Coccia’s (2026a) Figure 1, and the multi-country analyses use current WPR values.

^5^The G20 pool, with 19 countries, cannot supply *k* = 10.

^6^GBD region refers to the 21 regions of the GBD 2021 location hierarchy, mapped to 204 countries and territories.

^7^Coccia (2026a, p. 6) listed r=0.85 for “BIV to 12 months/autism rates” among the bivariate correlations, and reported r=0.85 again for the partial correlation controlling for vaccination coverage. On the log scale, his R-squared of 0.46 for the unadjusted model implies a bivariate correlation of 0.68.

^8^The “P=0.05” in Coccia (2026a, pp. 6-7) appears to be either a rounding error or a reporting error, and the February 2026 preprint reports P=0.016 (Coccia, 2026c). My bootstrap of the unadjusted model on the recovered values gave an interval of 0.061 to 0.334, which is reasonably close to Coccia’s (2026a) interval of 0.058 to 0.469.

^9^Coccia (2026a) stated “Infants in higher-autism-rate countries are vaccinated earlier—at a mean age of 4.9 months within the first year of life, compared with 5.9 months in the lower-autism-rate group” (p. 6). Under the before-12-months window, WHO schedules gave 3.18 and 3.90; including the 12-month visit gave 4.72 and 5.89. Based on this comparison, I inferred that Coccia’s (2026a) window appears to include 12-month doses. Under that interpretation, the United States value is equal to 15 *×* 20 / 12 / 4.167, which is consistent with Coccia’s (2026a) statement that infants in higher-autism-rate countries receive “about 15 vaccines and 20 doses” (p. 6).

^10^The arithmetic of the index exposed potential problems with Denmark and Norway. Their recovered values (0.187 and 0.225) imply *V × D* = 15 and 18 at appointments of 3, 5 and 12 months. With doses up to and including 12 months, influenza vaccine excluded and appointments fixed at 3, 5 and 12 months, I could not obtain either value under any of the definitions of *V* and *D* in **Table S1** if PCV and rotavirus vaccine were counted. With both left out, the attainable values were 3, 9, 15, 27, 45 and 75 for Denmark and 3, 12, 18, 48, 72 and 108 for Norway (and both values became attainable). However, both countries have included PCV in their routine infant schedules, at 3, 5 and 12 months, since 2006 (Norway) and 2007 (Denmark) (Statens Serum Institut, 2007; Vestrheim et al., 2008; World Health Organization, 2026). So Coccia’s (2026a) two lowest index values appear to omit at least one routinely given vaccine. These are the two points with the highest leverage (0.43 and 0.38; mean 0.17), and Denmark has the largest Cook’s distance (0.71). Notably, correcting them does not vacate the published estimate. Recounting both countries with PCV, and for Norway also rotavirus vaccine and the 6-week visit, gave index values of 0.45 and 1.00, and the estimated elasticity *increased* from 0.143 to 0.222.

^11^Earlier versions of the study (Coccia, 2025a, 2025b, 2026b, 2026c) used the same 12 countries as the published paper. A November 2025 preprint (Coccia, 2025b) used the number of vaccine types rather than BIV as the exposure and reported elasticities of 0.40 and 0.47. Preprints posted in January 2026 (Coccia, 2026b) and February 2026 (Coccia, 2026c) also included data for China and India. Coccia (2026b) stated that these countries “were excluded from the main analysis to avoid distortions in statistical analysis” and analyzed them separately “as specific cases”; the February 2026 preprint (Coccia, 2026c) described them as “specific case studies”. India’s schedule in those preprints (14 vaccines, 19 doses) resembles the schedules in the higher-autism group (“about 15 vaccines and 20 doses,” p. 6), but its autism estimate (507 per 100,000 in 2021) is lower than that of every country in the lower-autism group. Neither country appears in the text or analyses of Coccia (2026a), although the supplementary information still lists their schedule sources. Adding them to the analysis (using the counting rule closest to Coccia [2026a], current WPR values, and adjusting for coverage) changed the estimated elasticity from 0.155 (P=0.003) to 0.147 (P=0.006) when India was added alone, 0.116 (P=0.19) when China was added alone, and 0.096 (P=0.28) when both were added.

^12^Of note, the within-region estimates depend partly on Denmark and Norway, whose index values appear to omit at least one routinely given vaccine (footnote 10). With both countries recounted, the coverage-adjusted within-region elasticity was 0.015 (95% CI −0.150 to 0.179; P=0.83), and with both countries excluded it was 0.013 (95% CI −0.247 to 0.272; P=0.90) (**Table 6**). The point estimates remained close to zero, but the confidence intervals were much wider, and neither excludes Coccia’s (2026a) estimate of 0.16.

^13^One could also object that region is coincident with vaccine schedule intensity, so that adjusting for it removes part of the exposure of interest. But region explains only about half of the variance in the index across countries (52%), which leaves substantial variation in schedules within regions; and across the 21 regions, the regional means of the index and of autism are uncorrelated.

^14^The supplement lists only the web sources of the schedules. Some of these schedules are not national programs: Italy’s entry is the Lombardy regional calendar, South Korea’s entry is a district-office web page and a city file, and Japan’s entry is the Japan Pediatric Society’s recommended schedule.

