## Supplementary Appendix for "Vaccine schedule intensity and autism prevalence across countries: a reproduction and reanalysis of Coccia (2026a)"

### Contents


- Table S1. Dimensions of the 1,536 counting rules for the vaccine index ... 2
- Table S2. Values recovered from Figure 1 of Coccia (2026a) ... 3
- Table S3. Statistics reported by Coccia (2025a, 2026a), compared with the same statistics computed from the recovered values ... 4
- Table S4. Per-country index values recovered from Figure 1 and rebuilt under the best-matching counting rule ... 5
- Figure S1. Specification curve over the 1,536 counting rules ... 6
- Table S5. Named groupings and extreme-groups designs with $P<0.05$ ... 7
- Table S6. Sets of 12 countries chosen by a search algorithm to maximize or minimize the $t$ statistic ... 8
- Figure S2. Specification curve over all 3,084 sets of countries ... 9
- Table S7. Sensitivity of Coccia's (2026a) estimates to confounding, benchmarked against GBD region ($N=12$) ... 10
- Figure S3. Contours of the adjusted estimate and $t$ statistic for a hypothetical confounder, benchmarked against GBD region ... 11

**Table S1.** Dimensions of the 1,536 counting rules for the vaccine index

| Choice | Options | Levels |
|---|---|---:|
| Age window | Doses given before 12 months; doses given up to and including the 12-month visit | 2 |
| $V$, number of vaccines | Diseases targeted, with diphtheria, tetanus and pertussis counted separately; diseases targeted, with DTP counted as one; product families (alternative brands and combinations of the same administration type counted once); WHO product codes | 4 |
| $D$, number of doses | Administrations (one per product family per appointment age); rows of the WHO schedule; antigen-doses, with diphtheria, tetanus and pertussis counted separately; antigen-doses, with DTP counted as one | 4 |
| $AA$, mean age at vaccination appointments | Mean of the distinct appointment ages; mean age over all administrations (weighted by dose) | 2 |
| Influenza vaccine | Included; excluded | 2 |
| Rotavirus vaccine | Included; excluded | 2 |
| Pneumococcal conjugate vaccine | Included; excluded | 2 |
| Age assigned to birth doses when computing $AA$ | 0; 0.5; 1 month | 3 |
| Total | $2 \times 4 \times 4 \times 2 \times 2 \times 2 \times 2 \times 3$ | 1,536 |

Source: WHO/UNICEF immunization schedule data, routine (“General/routine”) doses only. Products outside the childhood series were excluded under every rule. Where a schedule lists alternative products for the same visit (for example, hexavalent and pentavalent vaccines), the definitions of $V$ by disease and by WHO product code count the union of what those products cover, which can raise $V$ for some countries under some rules. *Primary counting rule* (my most literal reading of Coccia [2026a]): doses before 12 months; $V$ = diseases, DTP separate; $D$ = administrations; $AA$ = mean of distinct ages; all routine vaccines included; birth = 0. *Rule (a)* (closest to the published estimates): doses up to and including 12 months; $V$ = WHO product codes; $D$ = antigen-doses, DTP as one; $AA$ = mean of distinct ages; influenza and pneumococcal vaccines included, rotavirus excluded; birth = 0. *Rule (b)*: as rule (a), but with $D$ = administrations and $AA$ weighted by dose.

**Table S2.** Values recovered from Figure 1 of Coccia (2026a)

| Country | Group | $\mathbf{BIV_{12}}$ | log $\mathbf{BIV_{12}}$ | Autism rate per 100,000 | log autism rate |
| --- | --- | ---: | ---: | ---: | ---: |
| Singapore | Higher autism | 4.200 | 1.435 | 1461 | 7.287 |
| Japan | Higher autism | 4.849 | 1.579 | 1450 | 7.279 |
| South Korea | Higher autism | 6.762 | 1.911 | 1450 | 7.279 |
| Australia | Higher autism | 4.624 | 1.531 | 1161 | 7.057 |
| Canada | Higher autism | 3.571 | 1.273 | 1070 | 6.976 |
| United States | Higher autism | 6.001 | 1.792 | 1050 | 6.956 |
| Sweden | Lower autism | 1.626 | 0.486 | 953 | 6.860 |
| Italy | Lower autism | 2.413 | 0.881 | 918 | 6.822 |
| Denmark | Lower autism | 0.187 | -1.675 | 892 | 6.794 |
| Norway | Lower autism | 0.225 | -1.492 | 770 | 6.646 |
| Finland | Lower autism | 0.937 | -0.065 | 764 | 6.638 |
| United Kingdom | Lower autism | 2.094 | 0.739 | 710 | 6.566 |

Values were recovered by locating the 12 points in the rendered figure and calibrating the axes against their tick marks (maximum calibration residual $<0.001$ log units). These are the data used to generate the estimates in **Table 1** of the main text. Vaccine coverage for the model adjusted for coverage was taken from WUENIC 2020 (mean of DTPCV3 and MCV1).

**Table S3.** Statistics reported by Coccia (2025a, 2026a), compared with the same statistics computed from the recovered values

| Quantity | Coccia (2026a), text or figure | Coccia (2025a), mean (SD) | Recovered values |
|---|---|---|---|
| Slope, unadjusted model | 0.14 | 0.14 | 0.143 |
| Intercept, unadjusted model | 6.83 | 6.83 | 6.830 |
| R-squared, unadjusted model | 0.46 | 0.46 | 0.455 |
| Mean of log $BIV_{12}$ (reference line in the figure) | 0.697 | | 0.700 |
| Mean of log autism rate (reference line in the figure) | 6.931 | | 6.930 |
| Autism rate, higher-autism group | 1,273.33 | 1,273.33 (200.67) | 1,273.6 (200.6) |
| Autism rate, lower-autism group | 834.3 | 834.33 (98.78) | 834.5 (98.9) |
| Log autism rate, higher-autism group | | 7.14 (0.16) | 7.14 (0.16) |
| Log autism rate, lower-autism group | | 6.72 (0.12) | 6.72 (0.12) |
| $BIV_{12}$, higher-autism group | 5 | 5.00 (1.18) | 5.00 (1.18) |
| $BIV_{12}$, lower-autism group | 1.25 | 1.25 (0.95) | 1.25 (0.95) |
| Log $BIV_{12}$, higher-autism group | | 1.59 (0.23) | 1.59 (0.23) |
| Log $BIV_{12}$, lower-autism group | | -0.19 (1.13) | -0.19 (1.13) |

Coccia (2025a) is a preprint version of the study; values are from his Tables 2 and 5 and from Table 3A of the supplementary information. Group values for the recovered data are means (standard deviations).

**Table S4.** Per-country index values recovered from Figure 1 and rebuilt under the best-matching counting rule

| Country | Recovered $\mathbf{BIV_{12}}$ | Rebuilt $\mathbf{BIV_{12}}$ | Ratio, rebuilt to recovered | $V$ | $D$ | $AA$ (months) |
|---|---:|---:|---|---:|---:|---:|
| Singapore | 4.20 | 2.67 | 0.63 | 7 | 24 | 5.25 |
| Japan | 4.85 | 3.20 | 0.66 | 7 | 30 | 5.46 |
| South Korea | 6.76 | 7.76 | 1.15 | 16 | 32 | 5.50 |
| Australia | 4.62 | 2.44 | 0.53 | 6 | 26 | 5.33 |
| Canada | 3.57 | 4.97 | 1.39 | 10 | 29 | 4.87 |
| United States | 6.00 | 5.80 | 0.97 | 13 | 29 | 5.42 |
| Sweden | 1.63 | 0.71 | 0.44 | 2 | 21 | 4.90 |
| Italy | 2.41 | 1.74 | 0.72 | 5 | 25 | 6.00 |
| Denmark | 0.19 | 0.19 | 1.00 | 1 | 15 | 6.67 |
| Norway | 0.22 | 0.68 | 3.04 | 2 | 20 | 4.88 |
| Finland | 0.94 | 1.22 | 1.30 | 4 | 22 | 6.00 |
| United Kingdom | 2.09 | 2.18 | 1.04 | 5 | 28 | 5.35 |

The best-matching rule was the one with the smallest root-mean-square error in log $\mathrm{BIV}_{12}$ across the 12 countries (0.50; correlation 0.90): doses up to and including 12 months; $V$ = WHO product codes; $D$ = antigen-doses, diphtheria, tetanus and pertussis separate; $AA$ weighted by dose; influenza and rotavirus vaccines included, pneumococcal excluded; birth = 0.

**Figure S1.** Specification curve over the 1,536 counting rules

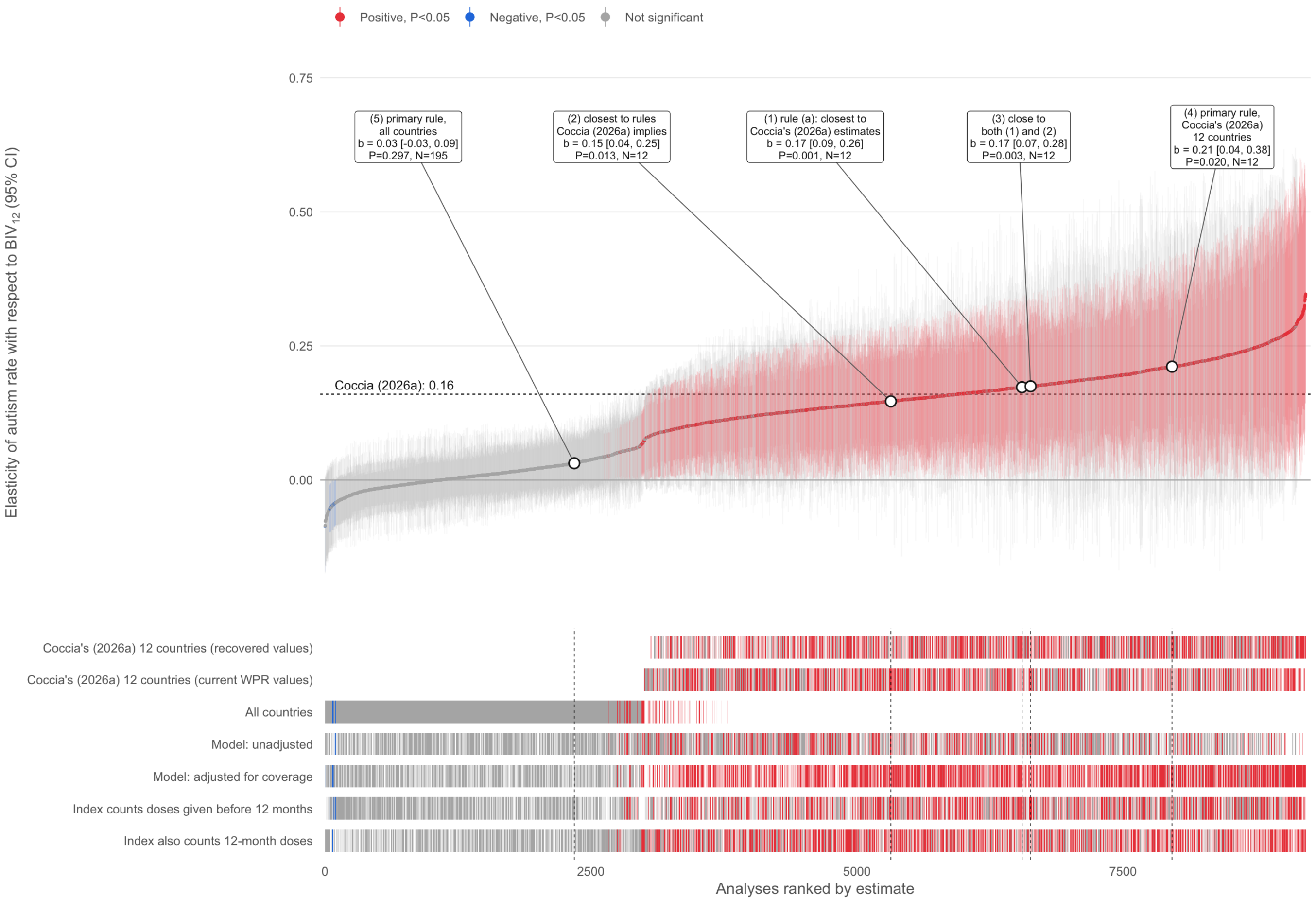


Specification curve over the 1,536 counting rules, three samples (Coccia’s [2026a] 12 countries with recovered values; the same 12 countries with current WPR values; all countries), and two regression models (unadjusted and coverage-adjusted): 9,216 analyses, sorted by estimate, with 95% confidence intervals. Color shows sign and significance. The lower panel shows which sample, model and age window each analysis used. Points 1 to 5 are marked analyses: (1) rule (a), the rule closest to the published estimates; (2) among rules that include 12-month doses and use the mean of distinct appointment ages with birth = 0 (as is implied by the mean ages Coccia [2026a] reported), the rule whose index values are closest to Figure 1 and whose group means of V and D are closest to Coccia’s (2026a) “about 15 vaccines and 20 doses versus 8 vaccines and 9 doses”; (3) among the same rules, the rule closest on this criterion and on the regression estimates combined; (4) the primary rule in Coccia’s (2026a) 12 countries with current WPR values; (5) the primary rule in all countries.

**Table S5.** Named groupings and extreme-groups designs with $P<0.05$

| Set of countries | N | b | 95% CI | P-value |
|---|---:|---:|---:|---:|
| WHO region, Americas | 35 | 0.342 | 0.154 to 0.530 | <0.001 |
| All countries outside the WHO European Region | 142 | 0.225 | 0.104 to 0.346 | <0.001 |
| WHO region, Africa | 47 | 0.159 | 0.003 to 0.314 | 0.046 |
| Coccia's (2026a) 12 countries | 12 | 0.155 | 0.067 to 0.244 | 0.003 |
| WHO region, Europe | 53 | -0.083 | -0.155 to -0.011 | 0.023 |
| WHO European Region: top 10 + bottom 10 by autism | 20 | -0.200 | -0.383 to -0.016 | 0.035 |
| WHO European Region: top 6 + bottom 6 by autism | 12 | -0.232 | -0.445 to -0.018 | 0.037 |
| WHO European Region: top 5 + bottom 5 by autism | 10 | -0.259 | -0.495 to -0.023 | 0.036 |

Sets with $P<0.05$ among 25 named groupings and 55 extreme-groups designs (top $k$ plus bottom $k$ countries by autism rate, $k = 3$ to 10, in seven pools). Counting rule fixed at rule (a); model adjusted for coverage; current WPR values; classical standard errors for $N<30$, HC1 otherwise. With GBD-region fixed effects (HC1 standard errors), the elasticities for the WHO-region groupings were -0.010 (95% CI -0.071 to 0.050; $P=0.74$) in the Americas, 0.048 (95% CI -0.010 to 0.106; $P=0.11$; $P=0.22$ with standard errors clustered on GBD region) outside the WHO European Region, 0.069 (95% CI 0.016 to 0.122; $P=0.010$) in Africa, and -0.025 (95% CI -0.076 to 0.025; $P=0.33$) in Europe. With standard errors clustered on GBD region (18 regions), the elasticity outside the WHO European Region had $P=0.005$ (wild cluster bootstrap $P=0.016$); the single WHO regions span five or six GBD regions each, too few for clustered standard errors.

**Table S6.** Sets of 12 countries chosen by a search algorithm to maximize or minimize the $t$ statistic

| Search | b | 95% CI | P-value | Countries (ISO codes) |
|---|---|---|---|---|
| High-income countries, minimizing $t$ | -0.433 | -0.465 to -0.400 | <0.001 | BGR BRB CRI DEU ISL ISR MCO NRU OMN POL PRT SMR |
| OECD, minimizing $t$ | -0.207 | -0.255 to -0.158 | <0.001 | BEL CRI EST FIN ITA LUX LVA NLD POL PRT SWE TUR |
| OECD, maximizing $t$ | 0.229 | 0.204 to 0.255 | <0.001 | AUS AUT CAN CHL CZE ESP IRL ITA KOR LUX MEX NZL |
| High-income countries, maximizing $t$ | 0.378 | 0.356 to 0.399 | <0.001 | BHR BHS BRB CRI HRV HUN KOR ROU SVK SVN URY USA |

The local search starts from a random set and swaps one country at a time while the $t$ statistic improves (increases or decreases, depending on the search goal). Same rule, model and outcome as **Table S5**.

**Figure S2.** Specification curve over all 3,084 sets of countries

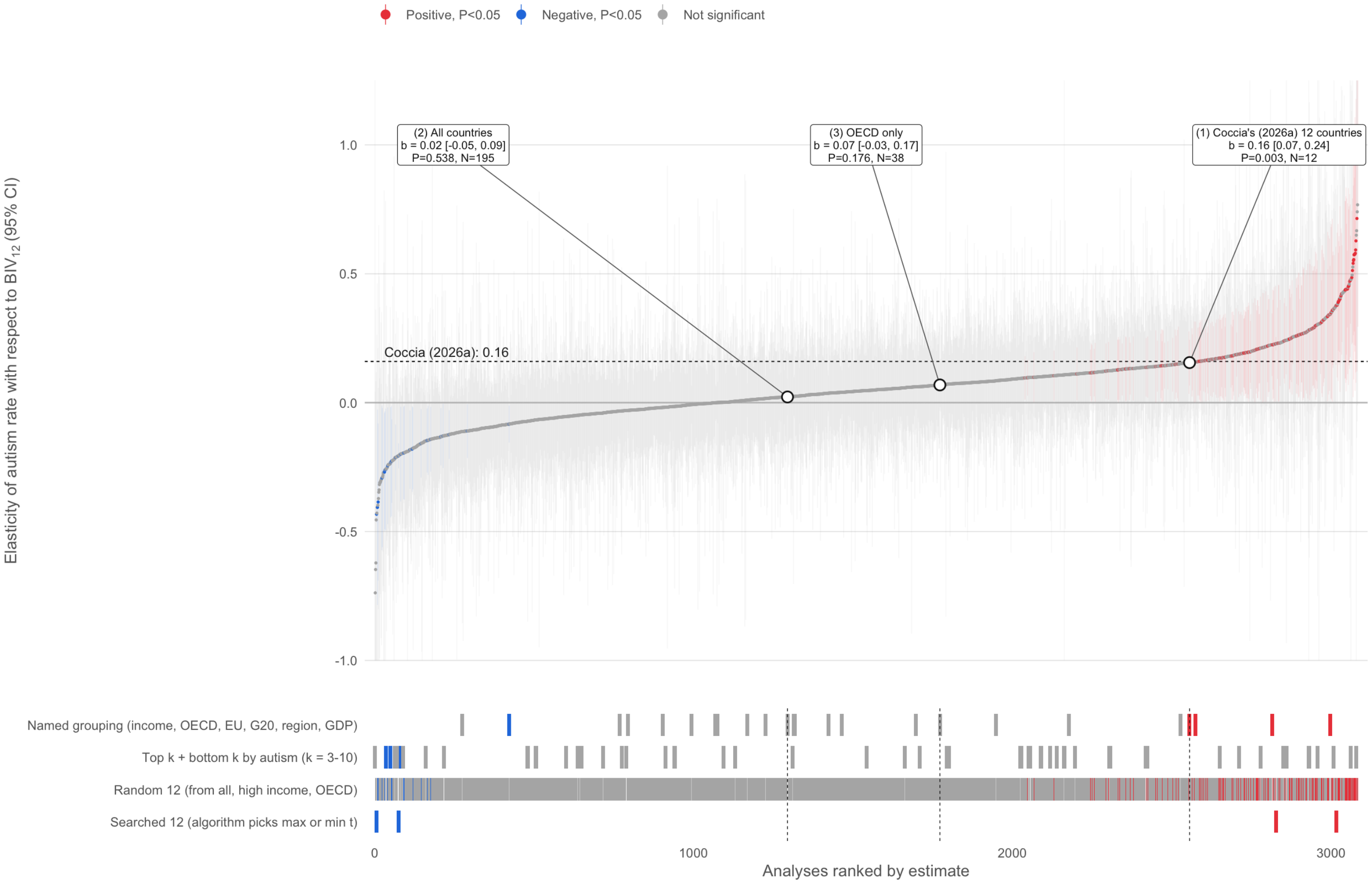


Sorted by estimate, with 95% confidence intervals. Counting rule fixed at rule (a); model adjusted for coverage; current WPR values for every country. Color shows sign and significance. The lower panel shows the kind of set: named groupings, extreme-groups designs, random sets of 12, and sets of 12 chosen by search. Marked points: (1) Coccia's (2026a) 12 countries; (2) all countries; (3) OECD.

**Table S7.** Sensitivity of Coccia's (2026a) estimates to confounding, benchmarked against GBD region (N=12)

| Model | b | $t$ | Partial R-squared, outcome ~ index | RV, to zero | RV, to P≥0.05 | Region: partial R-squared with index | Region: partial R-squared with outcome | Bound, confounder as strong as region | Estimate adjusted for region |
|---|---|---|---|---|---|---|---|---|---|
| Unadjusted | 0.143 | 2.89 | 0.46 | 0.59 | 0.15 | 0.59 | 0.82 | -0.026 | 0.004 |
| Coverage-adjusted | 0.155 | 4.62 | 0.70 | 0.76 | 0.51 | 0.69 | 0.70 | 0.031 | 0.037 |

Robustness values (RV) and bounds follow Cinelli and Hazlett (2020). Region partial R-squared values are conditional on the model's other covariates: coverage, and for the outcome also the index. With three region indicators, the bound is the largest bias a confounder of this strength could produce. The bound for the model adjusted for coverage is close to the region-adjusted estimate largely by construction: it is computed from region's own partial R-squared values, and among the 12 countries region acts almost as a single contrast (i.e., Western Europe against the rest).

**Figure S3.** Contours of the adjusted estimate and $t$ statistic for a hypothetical confounder, benchmarked against GBD region

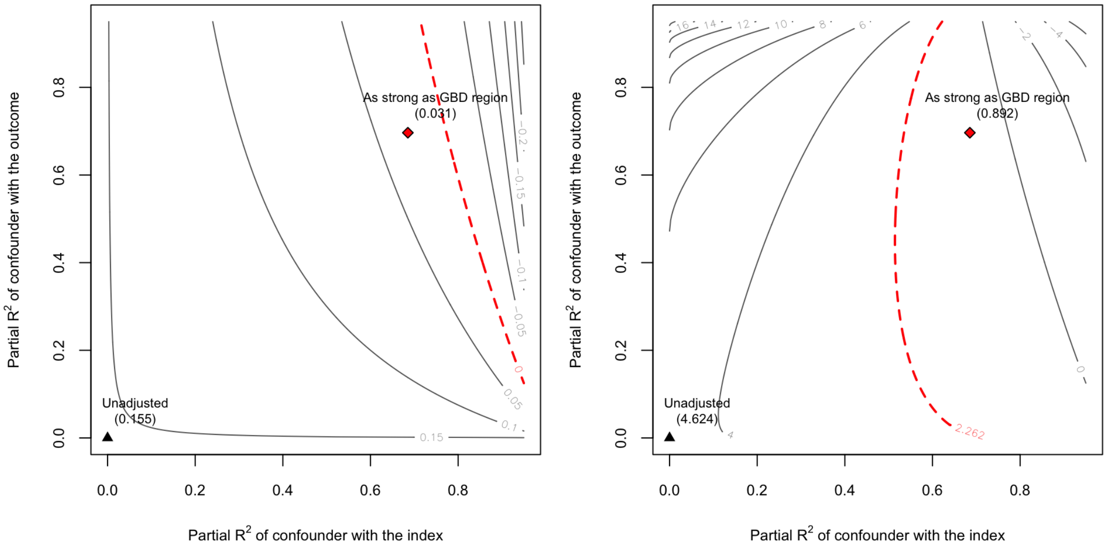


Contours of the adjusted estimate (left) and adjusted $t$ statistic (right) for the model adjusted for coverage, by the partial R-squared of a hypothetical confounder with the index (horizontal axis) and with autism (vertical axis). The red dashed line marks an estimate of zero (left) or the critical $t$ value (right). The diamond marks a confounder as strong as GBD region.
